# Contributions of functional near-infrared spectroscopy to early intervention for infants with hearing loss II: Aided infants with moderate or more sensory hearing loss

**DOI:** 10.64898/2026.12.02.26369323

**Authors:** Colette M. McKay, Julia Wunderlich, Monica Fakhry, Katherine R. Henshall, Darren Mao, Gautam Balasubramanian, Demi X. Gao

## Abstract

**Objectives:** This study evaluated the benefit for clinical management of functional near-infrared spectroscopy speech sound detection and discrimination tests to evaluate the functional hearing of aided infants with moderate or greater sensory hearing loss.

**Design:** Sixty-one Australian paediatric audiologists were recruited to form an expert panel. Nineteen anonymous infant cases (aged 2 to 13 months) were prepared and submitted to subpanels of at least 5 audiologists. Each case was presented in two versions to the same subpanel but with >2 months interval between and with different identity code: one version contained all available standard audiology results for that infant (obtained from the clinical manager and consisting of unaided estimated hearing, aided cortical evoked responses PEACH parent questionnaire scores if available); the other version contained the same standard results but with the addition of fNIRS detection and discrimination results. Audiologists rated their confidence in answering two clinical questions for each case: whether they thought that a) the aids were adequately programmed and b) the infants needed referral for cochlear implant candidacy.

**Results:** With the addition of fNIRS test results, confidence significantly increased (p = 0.007) for judging the adequacy of the aid programs. Five subpanels also changed their majority opinion from Yes to No re adequacy of the programs based on the fNIRS results. For the question of CI referral, the fNIRS results did not significantly alter the confidence of panels on average. In 8 cases with unaided hearing levels of 85 dB HL or above, for which referral is usually based on unaided hearing levels alone, fNIRS discrimination responses were absent, consistent with the expected referral decision. Seven of the remaining 11 cases with moderate or severe losses were considered to be not yet optimally aided by the panels, making referral decisions based on aided function inappropriate. In the remaining 4 infants, fNIRS discrimination responses to ba/bee were detected and responses to ba/ga were not always detected, consistent with the different degrees of contrast difficulty and their degree of hearing loss.

**Conclusions:** fNIRS detection and discrimination tests provided useful additional information about aided hearing function, which increased the confidence in verifying hearing aid prescriptions. The additional information provided by fNIRS testing can assist clinical management of infants with hearing loss in the early months when behavioural information is scanty and thus could help to fast-track interventions and improve outcomes.

## INTRODUCTION

Early provision of hearing aids for infants identified with hearing loss is critical for their language development and long-term quality of life (Ching et al., 2018; Pimperton & Kennedy, 2012). For a hearing aid to provide maximal benefit it must provide amplification that enables audibility of speech sounds and enable those speech sounds to be discriminated from each other, the latter factor being more critical for hearing loss of moderate or greater degree. If an accurately programmed hearing aid is not enabling clear discrimination of speech sounds, a cochlear implant (CI) may be an option that would enable better oral language development. In very young infants with sensory hearing loss (SHL) who have a hearing aid, objective measures such as cortical auditory evoked responses (CAEPs) and behavioural observations may be used to confirm that the infant is hearing critical speech sounds with their hearing aid. In older children and adults, the benefit for speech and language can be determined by behavioural speech understanding tests and language development assessments. However, these latter measures are not possible in very young infants. The need to wait until aided language development can be behaviourally assessed in infants is a key factor delaying appropriate intervention for infants who may have better outcomes with a cochlear implant. This study evaluated the clinical benefit of functional near-infrared spectroscopy (fNIRS) speech sound detection and discrimination tests to evaluate the functional hearing of aided infants with moderate or greater SHL.

fNIRS is a cortical imaging technique that measures haemodynamic changes in the cortex in response to stimuli such as sounds or changes in sounds. It has many potential attractions for use in infants. It is quiet, safe, can be performed in sleeping or awake infants, does not suffer from electrical artifacts, and has had extensive use in research to evaluate the language abilities of infants with normal hearing (e.g. Alexopoulos et al., 2022; Flo et al., 2019; Quaresima et al., 2012). To develop fNIRS as a clinical tool, however, it is necessary to develop test methods and analyses that provide clinically relevant accuracy in individual patients. A recent report (McKay et al., 2023) showed that novel fNIRS test methods and data analyses can yield up to 95% individual accuracy in infants with normal hearing. Additionally, analyses of morphology changes in sleeping infants (Lee et al., 2025; Lee et al., 2024), both over time during a test run and evoked by different intensities of sounds, or different degrees of discrimination difficulty, enables the possibility of using both statistical and morphological information when analysing fNIRS responses.

In this study, audiologists were provided with anonymised case studies of infants who had been provided with hearing aids. The case studies either included all standard audiological results available for that infant, or the same information plus a set of fNIRS test results. We tested the hypotheses that additional clinical information provided by fNIRS test results would increase the confidence with which audiologists could evaluate a) whether an infant’s hearing aids were adequately programmed and b) whether the infant needed referral for CI candidacy, compared to when they had access to only standard audiological test information.

## MATERIALS AND METHODS

The study was given ethical approval by the Royal Children’s Hospital ethics committee (#90457) and is part of a wider clinical trial as recorded on clinicaltrials.com (NCT05847426), which also included infants with auditory neuropathy and infants with a mild SHL. As the relevant clinical questions differ in those populations, the results for the different infant populations are published separately in companion papers (*Contributions of functional near-infrared spectroscopy to early intervention for infants with hearing loss. I: Infants diagnosed with auditory neuropathy; Contributions of functional near-infrared spectroscopy to early intervention for infants with hearing loss. III: Infants with a mild bilateral hearing loss*).

To avoid repeating methodological details that are common to all three papers some methods are summarised below and the reader is referred to Paper I for more detailed descriptions.

### Participants

Sixty-one Australian paediatric audiologists were recruited to form an expert panel for the overall clinical trial. They were assigned to subpanels to give opinions on anonymous infant cases as described in detail in Paper I, and to rate their confidence in their answers. For the infant population in this paper, audiologists with hearing habitation experience were assigned to the panels.

Nineteen case studies were developed for this infant population, 10 using infants aged 2 to 6 months (mean 4.2 months) who had fNIRS tests after initial hearing aid provision, but before further aid optimisation steps were undertaken, and 9 using infants aged 8 to 13 months (mean 10.2 months) whose hearing aids had been optimised as much as possible after the initial aid fitting and before fNIRS testing. The study was completed independently of the care that the infant received from their own clinical manager. The case studies used retrospective test results data: each infant had undergone fNIRS testing as described below, and standard audiology test results available at the fNIRS testing time were obtained from each infant’s managing Hearing Australia clinic. One infant in the pre-aid-optimisation group had attended two fNIRS sessions where different aided ears were tested and the two sessions were used for two case studies (#034 and #084). Two infants were tested both before aid optimisation (#068 and #088) and later after aid optimisation (#070 and #032, respectively), so contributed cases to both infant groups. Thus, there were 16 individual infants contributing to the 19 case studies.

### Procedures

Table 1 and Table 2 show the available standard audiological test results, and fNIRS test results that were presented to the audiologist panels in each case study for the younger infants (pre aid optimisation) and the older group (post optimisation), respectively.

**Table 1:** Details of standard and fNIRS test results that were presented in each infant case: Infants after initial aid fitting (before optimisation adjustments)

| **Study ID** | **Standard tests<br>Unaided ASSR (0.5, 1, 2, 4 kHz<br>Aided (binaural) CAEP<br>Aided PEACH** | **Aided fNIRS detection test /ba/** | **Aided fNIRS Discrimination test 65 dB SPL** |
|---|---|---|---|
| **#010** | ASSR LE 50, 60, 60, 60 dBeHL<br>RE 60, 70, 70, 60 dBeHL<br>CAEP /g/ and /s/ present 65 dB SPL | RE<br>80, 65 dB SPL present<br>50, 35, dB SPL absent | RE<br>ba/tea, ba/bee, ba/ga<br>all absent |
| **#012** | ASSR LE 70, 70, 60, 50 dBeHL<br>RE 70, 70, 70, 80 dBeHL<br>CAEP /g/ and /s/ present 65 dB SPL<br>PEACH normal range (6 m) | RE<br>65 dB SPL present | RE<br>ba/bee present<br>ba/tea, ba/ga absent |
| **#024** | ASSR LE 60, 65, 50, 45 dBeHL<br>RE 50, 55, 50, 55 dBeHL<br>CAEP /m/ present 65 dB SPL<br>/s/ absent 65, present 75 dBSPL | LE<br>65, 50, 35, dB SPL<br>All absent | LE<br>ba/bee, ba/ga absent |
| **#034** | ASSR LE 60, 60, 60, 60 dBeHL<br>RE 30, 55, 55, 60 dBeHL<br>CAEP /g/ and /s/ present 65 dB SPL | LE<br>65, 50, 35, dB SPL<br>All absent | LE<br>ba/bee, ba/ga absent |
| **#068** | ASSR LE 90, 90, 95, 100 dBeHL<br>RE 80, 75, 75, >110 dBeHL<br>CAEP /g/ and /t/ present 65 dB SPL<br>/s/ absent 65, present 75 dB SPL | RE<br>65 dB SPL, present | RE<br>ba/tea, ba/bee, ba/ga<br>All absent |
| **#076** | ASSR LE 75, 80, 80, 80 dBeHL<br>RE >75, 80, 70, 80 dBeHL<br>CAEP /m/ absent 65 dB SPL<br>/m/, /s/ absent 75 dB SPL | RE<br>35, 50, 65, dB SPL<br>All absent<br>80 dB SPL present | RE<br>Ba/bee, ba/ga absent |
| **#084** | ASSR LE 60, 60, 60, 60 dBeHL<br>RE 30, 55, 55, 60 dBeHL<br>CAEP /g/ and /s/ present 65 dB SPL | RE<br>35, 50, 65 dBSPL<br>All absent | RE<br>ba//bee, ba/ga absent |
| **#088** | ASSR LE 75, 90, 85, 85 dBeHL<br>RE 75, 80, 85, 85 dBeHL<br>CAEP /g/ absent 65, 75 dB SPL | LE<br>35, 50, 65 dB SPL<br>All absent | LE<br>ba/bee, ba/ga, ba/tea<br>all absent |
| **#116** | ASSR LE 35, 65, 85, 85 dBeHL<br>RE 75, 80, 85, 85 dBeHL<br>CAEP /g/, /t/ present 65 dB SPL<br>/s/ absent 65, 75, dB SPL | Binaural<br>65 dB SPL present | Binaural<br>ba/bee, ba/ga absent |
| **#140** | ASSR LE 75, 70, 70, 85 dBeHL<br>RE 75, 75, 80, 85 dBeHL<br>CAEP /s/ absent 75 dB SPL<br>/m/ absent 65, present 75 dB SPL | RE<br>50, 65, dB SPL<br>All absent | RE<br>ba/bee, ba/ga absent |

**Table 2:** Details of standard and fNIRS test results that were presented in each infant case: Infants after aid optimisation adjustments.

| **Study ID** | **Standard tests<br>Unaided ASSR 0.5, 1, 2, 4 kHz<br>Unaided VRA if available<br>Aided CAEP<br>Aided PEACH** | **Aided fNIRS<br>detection test /ba/** | **Aided fNIRS<br>Discrimination test<br>65 dB SPL** |
|---|---|---|---|
| **#004** | Unaided ASSR<br>LE <20, <20, <20, >60 dBeHL<br>RE 50, 50, 60, 70 dBeHL<br>CAEP RE<br>/s/ absent 65 dB SPL, present 75 dB SPL | RE<br>Present 65 dB SPL | RE<br>ba/bee present<br>ba/tea, ba/ga absent |
| **#016** | Unaided ASSR<br>LE 70, 70, 70, 70 dBeHL<br>RE 70, 80, 80, 80 dBeHL<br>CAEP binaural<br>/m/, /g/, /t/, /s/ all present 65 dB SPL<br>PEACH normal range (6 m) | RE<br>Present 50, 65 dB SPL<br>LE<br>Present 65 dB SPL | RE<br>Ba/bee present, ba/ga absent<br>LE<br>Ba/bee, ba/ga present |
| **#030** | Unaided ASSR<br>LE 60, 60, 65, 70 dBeHL<br>RE 110, 100, 110, 100 dBeHL<br>CAEP binaural<br>/t/ present 65, /g/ absent 55 dB SPL<br>/s/ absent 55, 65, 75 dB SPL | RE<br>absent 35, 50, 65 dB SPL | LE<br>ba/bee, ba/ga absent |
| **#032** | Unaided ASSR<br>LE 75, 90, 85, 85 dBeHL<br>RE 75, 80, 85, 85 dBeHL<br>CAEP LE<br>/s/ absent 65, 75 dB SPL<br>/g/ absent 65 /m/ present 75 dB SPL<br>CAEP RE /s/, /g/ absent 65, 75 dB SPL<br>PEACH normal range (9 m) | Not tested | RE<br>ba/bee, ba/ga, ba/tea absent |
| **#036** | Unaided ASSR<br>LE >90, >90, >90, >90 dBeHL<br>RE >90, >90, >90, 70 dBeHL<br>CAEP binaural<br>/g/, /t/, /s/ absent at 75 dB SPL<br>PEACH…subnormal…little awareness of sounds (10 m) | Not tested | RE<br>ba/bee, ba/ga absent |
| **#064** | Unaided VRA .25, 05, 1, 2, 4 kHz<br>LE & RE 60, 70, 80, 100, >110<br>CAEP /g/, /t/, /s/ absent 75 dB SPL<br>PEACH below normal range (12 m) | LE<br>/ba/ absent 65 dB SPL | LE<br>ba/bee, ba/ga absent |
| **#066** | Unaided ASSR<br>LE 35, 50, 50, 60 dBeHL<br>RE 35, 50, 50, 60 dBeHL<br>PEACH normal range (5 m) | RE<br>/ba/ present 65 dB SPL | RE<br>ba/tea, ba/bee, ba/ga present |
| **#070** | Unaided ASSR<br>LE 90, 90, 95, 100 dBeHL<br>RE 80, 75, 75, >110 dBeHL<br>CAEP binaural /g/, /t/ present 65 dB SPL<br>/s/ absent 65 /m/ present 75 dB SPL<br>LE 65 dB SPL /t/ present, /s/ absent<br>RE 65 dB SPL /t/ present, /s/ absent<br>PEACH below normal range (10 m) | RE<br>/ba/ present 50, 65, 80 dB SPL, absent 35 dB SPL | RE<br>ba/tea, present ba/ga absent |
| **#110** | Unaided VRA 1, 2, 4 kHz<br>LE & RE 60, 55, 55<br>PEACH normal range (12 m) | LE<br>/ba/ present 65 dB SPL | LE<br>ba/bee present, ba/ga absent |

#### Standard audiology tests

In Hearing Australia clinics, where these infants are cared for, aided testing consists of CAEPs with the HearLab system (Bach et al., 2014) to evaluate presence or absence of cortical responses at 65, 55 or 75 dBSPL with stimuli selected from /m/, /g/, /s/ and /t/. A PEACH evaluation (Parents’ evaluation of aural/oral performance in children (Ching & Hill, 2007)) is also performed to monitor functional hearing progress after the aid has undergone an optimisation process. Information about unaided hearing levels was also provided to the panels, consisting of ASSR estimated thresholds at frequencies 0.5, 1, 2, and 4 kHz in each ear, or behavioural thresholds obtained by Visual Reinforcement Audiology (VRA) if available. For individual infants, complete test battery results were not always obtained by the test date.

#### fNIRS tests

The fNIRS detection and discrimination tests carried out for this population were the same as described in details in Part I except they were performed in the aided condition (sometimes bilaterally and sometimes for individual ears), and sounds were presented via a loudspeaker instead of earphones. For individual-ear tests, the aid in the non-test ear was turned off and that ear blocked. The NIRScout system (NIRx, Berlin, Germany) was used with an optode montage covering left and right auditory and prefrontal regions of interest as described in (Lee et al., 2025; Lee et al., 2024). The detection and discrimination tests used a block presentation design as described in detail in Lee et al. (2024) with the stimulus blocks separated by silence in the detection test and separated by the standard sound in the discrimination test. The detection stimulus blocks consisted of 5.4 s of repeated /ba/ sound, presented at 65 dB SPL and in many cases also at higher or lower levels. The discrimination blocks, containing alternating standard (/ba/) and contrast sounds selected from [/tea/, /bee/, /ga/] and separated by repeating /ba/ sounds, were always presented at 65 dB SPL with at least two contrasts applied in random order as described by Lee et al. (2025).

The fNIRS raw data was pre-processed as described by Lee et al. (2024) to limit the effect of movement artifacts, remove unwanted physiological responses and to convert raw signals to relative changes in oxygenated and de-oxygenated haemoglobin (HbO and HbR respectively). As described in Part I, each detection or contrast stimulus response was considered present or absent using a combination of subjective information (based on morphology) and objective information (based on the automatic statistical algorithm described in McKay et al. (2023)).

#### Case preparation

Two subcases were constructed for each case and sent to the same subpanel: one containing only standard audiology results (ID coded Mxxx) and one containing *both* standard and fNIRS test results (ID coded Pnnn). Strategies to prevent the panel from recognising that the two subcases were about the same infant are described in Part I. Each case was given the same brief history: “Assume that the baby is healthy (no other medical conditions), normally developing and lives in an English-speaking family in a metropolitan area in Australia”. In this paper, the matched P and M cases will be identified with the same numerical ID (e.g. infant #010 will have two case versions, M010 and P010), although they had different numerical IDs when sent to the panels.

#### Questionnaire and analysis

For each case, audiologists were asked to answer the following two questions:

1. Based on all the information provided about how the child hears with their hearing aid, is the hearing aid adequately programmed for the child? Y/N How confident are you this opinion? Confidence (0-100)
2. Based on all the information provided about how the child hears with their hearing aids, does this child need a referral for assessment of cochlear implant candidacy? How confident are you this opinion? Confidence (0-100)

Additional space for optional free-text comments was provided.

Before analysis, confidence ratings for each question were transformed using the arcsine-square-root transformation to reduce floor and ceiling effects. For each case, the transformed ratings for each question were averaged across the audiologists in the panel separately for the linked M and P subcases.

## RESULTS

Table 3 shows the mean and standard deviation (SD) of the transformed confidence ratings for each case and question, along with the numbers of “yes” or “no” answers to the questions.

**Table 3.** Answers to questions and mean and standard deviation (SD) of transformed confidence for the two questions and each case. Group 1: infants after first aid fitting. Group 2: Infants after aid optimisation.

| **Study ID** | **Q1 Confidence<br>Mxxx<br>Mean (SD) Y/N** | **Q1 Confidence<br>Pxxx<br>Mean (SD) Y/N** | **Q2 Confidence<br>Mxxx<br>Mean (SD) Y/N** | **Q2 Confidence<br>Pxxx<br>Mean (SD) Y/N** |
|---|---|---|---|---|
| #010 | 66.5 (11.9) 6Y/0N | 70.7 (11.6) 2Y/4N | 67.8 (12.4) 1Y/5N | 69.6 (13.5) 2Y/4N |
| #012 | 56.6 (14.4) 5Y/1N | 60.1 (14.1) 3Y/3N | 62.4 (10.1) 3Y/3N | 59.2 (8.9) 4Y/2N |
| #024 | 58.4 (7.6) 2Y/4N | 64.6 (4.9) 1Y/5N | 64.4 (10.8) 0Y/6N | 55.1 (7.1) 3Y/3N |
| #034 | 60.8 (22.5) 6Y/0N | 62.5 (19.5) 2Y/4N | 72.7 (10.0) 0Y/6N | 66.1 (17.0) 0Y/6N |
| #068 | 61.7 (13.5) 3Y/3N | 68.0 (14.6) 2Y/4N | 68.7 (6.1) 6Y/0N | 73.7 (8.7) 6Y/0N |
| #076 | 73.7 (10.1) 1Y/7N | 70.0 (10.0) 1Y/7N | 76.0 (9.0) 8Y/0N | 72.3 (13.8) 8Y/0N |
| #084 | 68.5 (12.6) 7Y/0N | 65.0 (11.4) 3Y/4N | 70.0 (13.1) 1Y/6N | 62.5 (12.2) 1Y/6N |
| #088 | 80.2 (9.9) 0Y/6N | 75.2 (9.0) 1Y/5N | 84.3 (6.8) 6Y/0N | 81.5 (8.6) 6Y/0N |
| #116 | 59.2 (9.1) 5Y/1N | 63.3 (2.9) 2Y/4N | 67.2 (14.5) 5Y/1N | 67.9 (19.7) 6Y/0N |
| #140 | 68.2 (16.3) 1Y/4N | 74.2 (12.9) 0Y/5N | 64.7 (17.1) 5Y/0N | 76.1 (11.6) 5Y/0N |
| **Group 1 Mean** | **65.4** | **67.4** | **69.8** | **68.4** |
| #004 | 59.0 (10.4) 0Y/6N | 62.2 (6.0) 0Y/6N | 72.2 (13.3) 1Y/5N | 65.0 (10.9) 3Y/3N |
| #016 | 58.3 (26.6) 5Y/1N | 68.1 (7.7) 5Y/1N | 53.8 (26.1) 2Y/4N | 67.8 (13.1) 2Y/4N |
| #030 | 65.6 (6.7) 3Y/3N | 66.2 (7.0) 3Y/3N | 73.6 (6.3) 6Y/0N | 78.7 (9.5) 6Y/0N |
| #032 | 66.2 (10.9) 1Y/5N | 68.5 (10.2) 0Y/6N | 82.6 (12.6) 6Y/0N | 75.8 (14.3) 6Y/0N |
| #036 | 73.6 (16.9) 0Y/7N | 75.9 (15.9) 0Y/7N | 85.1 (10.0) 7Y/0N | 85.2 (7.7) 7Y/0N |
| #064 | 75.7 (9.9) 0Y/5N | 76.6 (11.7) 0Y/5N | 78.6 (10.3) 5Y/0N | 76.4 (12.7) 5Y/0N |
| #066 | 65.1 (5.6) 5Y/0N | 71.0 (11.5) 5Y/0N | 79.1 (10.6) 0Y/5N | 74.3 (10.3) 0Y/5N |
| #070 | 63.9 (14.7) 2Y/5N | 62.1 (5.7) 3Y/4N | 70.8 (12.7) 7Y/0N | 67.5 (10.4) 7Y/0N |
| #110 | 60.5 (12.5) 5Y/1N | 61.9 (7.6) 2Y/4N | 64.4 (16.5) 0Y/6N | 68.1 (11.9) 1Y/5N |
| **Group 2 Mean** | **65.3** | **68.1** | **73.4** | **73.2** |

Y = Yes; N = No

### Q1. Are the hearing aids adequately programmed for the infant?

For a “yes” response to this question, audiologists in Hearing Australia would normally be looking for the presence of CAEP responses at 65 dB SPL, and, when available, a PEACH score in the normal range. The fNIRS detection test at 65 dB SPL provides similar information to the CAEP detection test, looking for aided responses to speech sounds at a conversational level. In most cases, infants also underwent the fNIRS detection test at lower and/or higher levels. A lack of fNIRS discrimination responses could either be due to inadequate gain (especially after initial fitting and before optimisation processes) or to poor speech discrimination ability *per se*. Therefore, the fNIRS discrimination results should be interpreted alongside the evidence of audibility of the contrast sounds.

To first test for any difference between the two infant groups for the effect of fNIRS on confidence ratings, the mean change in transformed confidence (mean P score minus mean M score) was calculated for each infant case, and an independent t-test performed with group as the factor, which showed no significant group difference (p = 0.4). Therefore, the two groups were combined to test the hypothesis that the confidence was significantly greater for the P cases compared to the paired M cases using a one-tailed paired t-test. The results showed a significantly increase in mean confidence when fNIRS was included compared to when using standard tests alone (n = 19, p = 0.007).

Considering Table 3, audiologists within a panel were not always consistent in their “yes” or “no” opinion about the adequacy of the aid fitting (only 7/19 M cases and 5/19 P cases) and there was a wide variance in individual confidence within the panels. It is of interest, however, to look in more detail at the cases for which the majority opinion *changed* when fNIRS test results were added. Four of five such cases were in the younger group after initial aid fitting. In those four cases (#010, #034, #084, #116) the majority opinion changed from “yes” to “no”. For #010 and #116, both fNIRS and CAEP detection responses were present at 65 dB SPL. However, neither infant showed any discrimination responses at 65 dB SPL. Furthermore, #010 had absent detection responses at levels below 65 dB SPL indicating likely inadequate gain. Cases #034 and #084 are the same infant and so the standard test results are the same in each case, whereas the matched P cases included fNIRS results from different individual ears. In both ears fNIRS showed absent detection responses at 65 dB SPL in apparent conflict with the binaural CAEP responses at the that level. The fact that fNIRS testing in *both* individual ears failed to elicit a detection response at 65 dB SPL and at lower levels suggests that inadequate gain is the likely reason for the inconsistency with CAEP if the true aided hearing thresholds were close to 65 dB SPL.

In the group of older infants, after aid optimisations, only one case (#110) elicited a change of majority opinion when fNIRS results were included, changing answers from a majority “yes” opinion to a majority “no” opinion, presumably due to the failure to elicit a fNIRS discrimination response for ba/ga.

In summary, the addition of fNIRS tests showed significantly increased confidence in judging whether hearing aids were adequately programmed. Furthermore, in 5 cases, the fNIRS results elicited a change of majority response from “yes” to “no”.

### Q2. Does the infant need a CI referral?

To answer this question, audiologists would be first considering the unaided hearing levels. In the Australian context, infants with a profound loss are generally always referred for assessment for CI candidacy. This guideline would apply both before and after aid optimisation and opinions for referral are unlikely to be swayed by functional assessment of aided hearing in that group. However, for infants with less severe hearing loss (i.e. moderate to severe), the standard procedure is to first have a hearing aid trial and to monitor the infant’s aided hearing and language progress using the PEACH assessment. In this study, we hypothesised that the fNIRS discrimination test results would help to ascertain whether a cochlear implant is likely to be more optimal for language development than a well-programmed hearing aid.

Overall, there was no significant difference in the effect of adding fNIRS results on confidence between the two groups of infants for Q2 (p = 0.7) and no significant change in confidence for the combined groups when additional fNIRS results were included (n = 19, p = 0.4). However, for this question, it makes more sense to separate out the infants for whom the CI referral question would be wholly based on unaided hearing levels from those whose referral would rely on functional hearing and language progress with a hearing aid.

There were 8 infants across both groups with ASSR thresholds above 80 dBeHL at more than one frequency including #068, #088, #116 in the younger group and #030, #032, #036, #064, #070 in the older group. In all 8 cases the aided fNIRS discrimination responses were absent and supported the expected CI referral opinion based on unaided hearing levels.

For the remaining 11 cases with moderate to severe hearing loss, the question of CI referral would depend *first on knowing that the aid was adequately programmed* (making functional aided assessment meaningful for potential candidacy). For the seven such infants in the younger group, 6 had evidence indicating a need for more gain. The seventh, #012, showed CAEP and fNIRS detection responses at 65 dB SPL (but not tested below this level). Their borderline unaided hearing levels (70-80 dBeHL) evoked divided opinion on CI referral despite the “normal” aided CAEP results, and the absence of some fNIRS discrimination responses shifted the mean opinion towards CI referral.

In the older age group, 4 infants had moderate to severe hearing loss, of which one (#004) had elevated CAEP responses suggesting a need for further aid adjustment. Infants #066 and #110 have moderate hearing losses, with fNIRS detection present at 65 dB SPL and PEACH scores (at 5 and 12 months, respectively) within the normal range. Those M panels uniformly voted “no” for CI referral as per the standard guideline with normal PEACH scores and moderate hearing loss. fNIRS discrimination for infant #066 was excellent so did not change panel judgements whereas a missing discrimination response for infant #110, changed the judgement to “yes” for only one panel member. The remaining case (#016) had a severe loss with aided CAEP responses at 65 dB SPL and PEACH in the normal range (at 5 months). Judging from the provided comments, “no” responses for were based on the guidelines (with “normal” CAEP and PEACH) and “yes” responses were based on the degree of loss and wanting to refer for CI assessment anyway ‘in case it was needed’. The fNIRS test results in this case showed good ba/bee discrimination but with ba/ga absent in one ear only. With the addition of the fNIRS results, two panel members changed their opinion but in opposite directions, making the P and M panels similarly divided in opinion.

In summary, all 8 profound cases, for which unaided hearing levels alone made CI referral relatively automatic according to guidelines, showed absent fNIRS discrimination results. In the 11 moderate and severe cases, 7 had aided detection results that suggested the aids needed further adjustment, making Q2 difficult to judge validly. Of the remaining 4 cases, 2 had severe hearing levels (70-80 dBHL) and fNIRS discrimination responses that were present for ba/bee and absent for the more difficult ba/ga, and 2 had moderate hearing levels with discrimination results also good for ba/bee and with ba/ga discrimination usually present.

## DISCUSSION

### Validating the hearing aid gains

Objective measures such as tone-burst ABR and ASSR can be used to estimate unaided hearing levels and thus estimate a prescription for an infant’s first hearing aid. However, both methods leave up to 15 dB of potential inaccuracy, depending on frequency and hearing level (Huang et al., 2025; Sininger et al., 2018; Woei et al., 2023). Until such age as reliable behavioural threshold measures are available, these objective measures must be used for setting hearing aid gains. It is important, then, to evaluate and monitor aided hearing in these infants to ensure that important speech sounds are audible until accurate behavioural thresholds can be obtained. The preponderance of clinicians in our panels who viewed the aids as not adequately programmed based on the aided CAEP and/or fNIRS detection responses (Table 3), especially in the younger group with the initial aid settings, underlines the critical importance of an objective test of aided hearing. In this study, we showed that aided fNIRS tests improved the confidence in which audiologists can judge the adequacy of hearing aid prescriptions in infants compared to when only using CAEP responses at 65 dB SPL. Without either of these cortical tests, clinicians are essentially flying blind until an infant is old enough for reliable behavioural testing.

In the Australian context, HearLab is used to detect presence or absence of aided CAEP responses to short (20-30 ms), conversational level stimuli that are relatively frequency specific. While detection at 65 dB SPL ensures audibility at that level, it does not necessarily show that the aid gain is optimal. Ideally, testing at lower levels would be more useful to estimate whether the aid gains are adequate. For example, Baydan et al. (2019) found that the HearLab responses at 55 dB SPL were most correlated (r = 0.86) with aided behavioural hearing thresholds than responses at higher levels. There are three instances in our results (#010, #016, #070) where the fNIRS response was present at 65 dB SPL *and* testing was also done at lower levels. One of those infants (#010) did not have a response at 50 dB SPL, potentially indicating that the gains were inadequate and they did not show any discrimination responses despite having only a moderate loss, whereas the other two (#016, #070) had responses at 50 dB SPL and relatively good discrimination responses.

It is notable that the presence or absence of the fNIRS detection response to /ba/ at 65 dB SPL was highly consistent with the presence or absence of the CAEP responses at 65 dB SPL in the low-to-mid frequencies (with the exception of one infant (#034/#084) noted in the results section). It is therefore likely that, if CAEP technology were not available or feasible, fNIRS testing could replace CAEP testing. Advantages of fNIRS over CAEP are that: a) the stimulus does not need to be very short, making it more ecologically valid; b) it is a cortical response that is easy to test in the sleep state, making it practical for very young infants; c) it is easy to determine discrimination responses in the same test session and d) can be equally successfully used to assess aided hearing for CI users and infants with auditory neuropathy.

However, this proof-of-principle study shows that, even with the use of these cortical responses, confidence remained modest at best, and more progress is needed to help clinicians to confidently optimise and verify hearing aid programs in the early months with fNIRS. A method was recently introduced by (Gao et al., 2026) to estimate the perceived loudness of a sound using the response morphology, which changes with the strength of the response as a brain arousal system becomes engaged for louder sounds or stronger discrimination contrasts (Lee et al., 2024). If we applied the principles proposed by Gao et al., (2026) to aided responses, we would expect that, if the aid were well programmed, 65 dB SPL input (i.e. a common conversational level) should evoke a very similar loudness for a hearing-impaired infant as the loudness perceived by a normal-hearing infant for that intensity. Figures 1 and 2 show two examples in which applying this principal sheds additional light and interpretation on the overall results. Figure 1 shows infant #010’s right-ear aided detection responses (averaged across 10 trials) for 3 input levels for, for which 80 dB SPL and 65 dB SPL were deemed to be present and 50 dB SPL absent. The 65 dB SPL response, unlike the 80 dB SPL response, showed a late latency positive-only HbO response with no negative component consistent with the morphology seen in normal-hearing infants for very soft sounds. This observation is consistent with the 50 dB SPL response being deemed absent, and the absent discrimination responses, despite both fNIRS and CAEP detections being present at 65 dB SPL. Figure 2 (left panel) shows the aided detection responses of infant #070 at the three levels which were deemed to have a significant response. The right panel shows the model-estimated perceived “normal hearing equivalent loudness” evoked by these levels, using the method of Gao et al., (2026). The estimated loudness perceived increases with input intensity in a non-linear fashion as would be expected for hearing aid input/output functions for this severe hearing loss. This infant’s hearing aid is providing good audibility, so their absent Ba/Ga response is not due inadequate gain.

**Figure 1.**
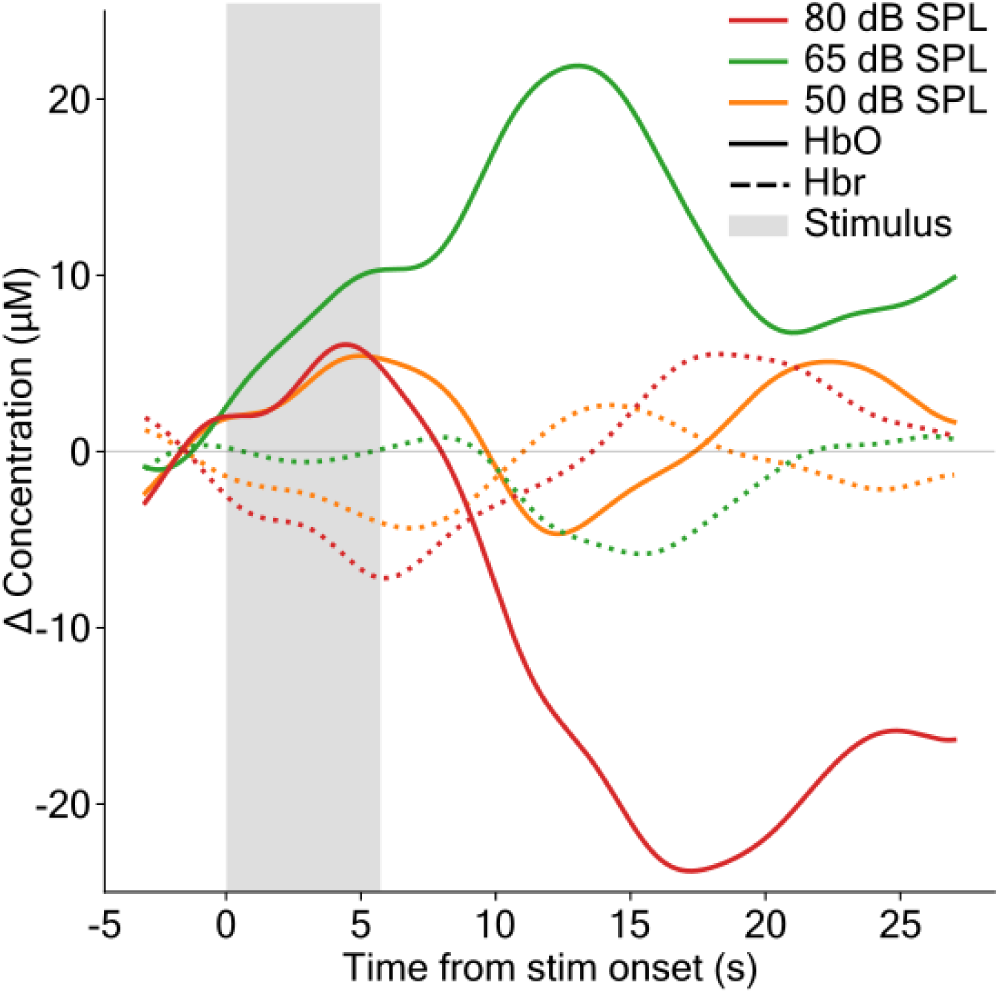
The right-ear aided detection responses for 3 input levels for infant #010 (averaged across channels and trials). The response to 50 dB SPL input was deemed absent. Note the different morphology of the significant responses to 65 and 80 dB SPL input, with absence negative arousal component for 65 dB SPL input.

**Figure 2.**
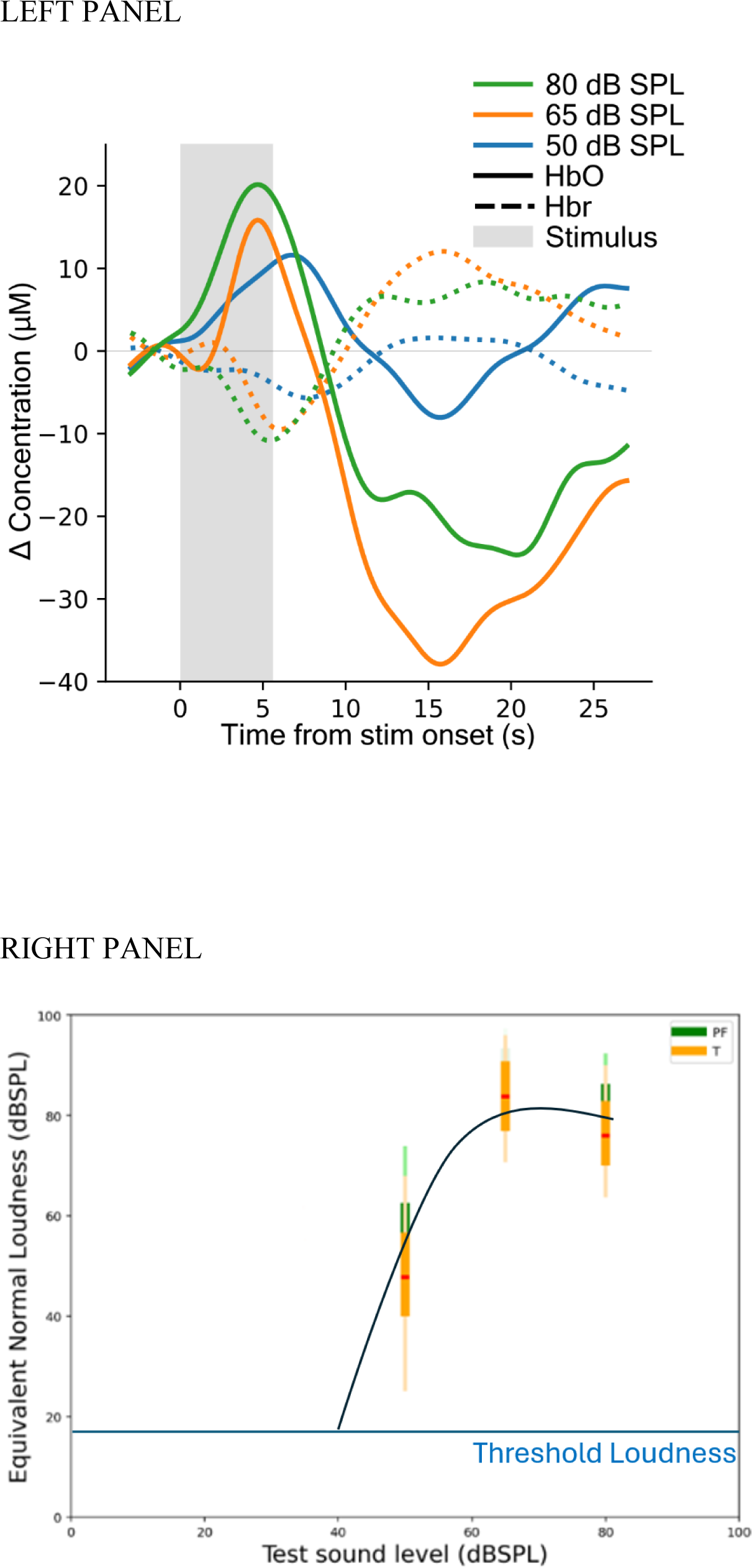
Left panel: The left-ear aided responses of infant #070 (left panel) averaged across channels and trials. Right panel: A graph showing the estimated normal equivalent perceived loudness - derived from the morphology using the model of Gao et al. (2026) - versus the input signal level. The dotted line is an arbitrary fitted line for illustration purpose only.

### Referring for CI candidacy evaluation

In the results section, we separately discussed the infants for whom this question likely depends wholly on their unaided hearing levels and those with hearing levels in the range where referral is usually based on the results of a hearing aid trial. For those with a profound hearing loss, the aided fNIRS discrimination test showed absent responses consistent the expected CI referral. For infants with moderate or severe hearing levels, appropriate CI referral is often delayed due to the need to wait, both for more accurate behavioural hearing assessment and then for aided language development progress to be assessed.

An objective test of aided speech sound discrimination, such as the fNIRS discrimination test, can help to confirm whether the hearing aids are facilitating language development optimally at a much earlier age (i.e. as soon as an aid is provided). However, our study has highlighted a complication of this simple story that has critical clinical implications: it is essential to know that *the aids are optimally programmed* if aided assessments of language ability (whether with fNIRS or with a behavioural PEACH questionnaire) are to be used to make decisions for CI referral. An under-fitted hearing aid will affect language development just as surely as poor speech discrimination *per se*. Of our 11 cases with moderate or severe hearing levels, only 4 appeared to have good audibility as evidenced by both fNIRS and CAEP present at 65 dB SPL. Of those, all 4 exhibited ba/bee discrimination ability, with ba/ga discrimination absent for the 2 with severe losses and partially present for the 2 with moderate losses. This result, along with absent ba/bee discrimination for profound losses, is what would be expected from studies with older children or adults, that show that show that phoneme discrimination ability decreases with hearing loss along with speech understanding (Dubno et al., 1984; Fogerty et al., 2020), and that consonant place of articulation (such as ba/ga) is one of the most difficult discriminations for people with hearing loss (e.g. Schumann & Ross, 2022). These limited results, indicate the potential for the fNIRS discrimination test to be a useful indicator of hearing aid functional benefit once the aid gains have been optimised.

## CONCLUSIONS

The addition of aided fNIRS detection and discrimination test results for infants with hearing aids significantly increased the confidence of audiologists in deciding whether the aids were adequately programmed. In this set of infants, the fNIRS detection tests at 65 dB SPL gave similar information to the HearLab CAEP tests, and could, in principle replace CAEP testing if the latter is challenging or not available. This is especially the case in very young infants who can be tested in the sleep state with fNIRS. More detailed clinical information may be obtained when performing detection tests at a lower level or by estimating loudness from the fNIRS response morphology, to better assess the adequacy of hearing aid gains. Further research is needed to validate the use of this additional information.

The use of the fNIRS discrimination test for assisting with decisions for CI candidacy referral is a promising way to fast-track implantation for those in need. However, any discrimination test (or language development test) can only be unambiguously interpreted if it is already known that the hearing aid gains are optimal. Future research should focus on the development of fNIRS methods and guidelines to validate hearing aid gains. With better confirmation of hearing program adequacy, a larger and longitudinal infant data set would be needed to develop clinical guidelines for how fNIRS discrimination tests might be used to predict potential future benefit from hearing aids and therefore guide and fast-track CI referral when needed.

## Data Availability

All data produced in the present work are contained in the manuscript.

## ACKNOWLEDGEMENTS

This study was supported by the Victorian State Government via the Victorian Medical Research Acceleration Fund. We thank the audiology clinics in Hearing Australia, Royal Children’s Hospital, Royal Victorian Eye and Ear Hospital, and Barwon Health as well as various Victorian diagnostic clinics for their help in recruiting newly diagnosed infants with AN, and the audiologists from around Australia who volunteered to be part of our expert panel. The Bionics Institute acknowledge the support it receives from the Victorian State Government through its operational infrastructure support program.

## Data Sharing

All relevant data is contained in the tables in the manuscript

